# Subjective memory concerns are not just about memory: association with older drivers’ self-rated driving ability

**DOI:** 10.64898/2026.12.09.26370101

**Authors:** Satoshi Kurita, Kaarin J Anstey, Joanne M Wood, Kenji Harada, Masanori Morikawa, Chiharu Nishijima, Kazuya Fujii, Daisuke Kakita, Hiroyuki Shimada

**Affiliations:** Center for Gerontology and Social Science, Research Institute, National Center for Geriatrics and Gerontology, Obu City, Japan; School of Psychology, Faculty of Science, University of New South Wales, Sydney, NSW, Australia; UNSW Ageing Futures Institute, University of New South Wales, Sydney, NSW, Australia; Neuroscience Research Australia, Randwick, NSW, Australia; Centre for Vision and Eye Research, Queensland University of Technology, Brisbane, QLD, Australia; Japan Society for the Promotion of Science, Tokyo, Japan; Department of Medical Sciences, Medical Science Division, Graduate School of Medicine, Science and Technology, Shinshu University, Matsumoto, Japan

**Keywords:** Subjective memory concerns, Subjective cognitive decline, Cognitive impairment, Behavioral manifestations, Older drivers, Safe driving, Driving anxiety

## Abstract

**INTRODUCTION:** This study aimed to examine the associations of subjective memory concerns (SMC) with self-perceived declines in driving ability among older drivers.

**METHODS:** This is a cross-sectional study from community-dwelling older drivers (n=12282, 72.5 ± 5.2 years old, and 42.7% female). SMC was assessed using five yes/no questions, and the SMC score was calculated (range, zero to five). Self-perceived decline in driving ability was assessed using a yes/no question: “Do you feel a decline in your driving ability compared to 2 years ago?”

**RESULTS:** Logistic regression analysis adjusted for covariates showed that SMC score was associated with increased odds ratio (OR) of self-perceived decline in driving ability (OR, 1.84 for 1 item to 8.13 for 5 items; P for trend < 0.001).

**DISCUSSION:** Our findings suggest that SMC in older adults is not limited to memory symptoms but may serve as behavioral markers of perceived declines in driving safety.

## 1. Background

Subjective memory concerns (SMC), a memory-specific manifestation within the broader concept of subjective cognitive decline (SCD), represent a pre-clinical stage of mild cognitive impairment and dementia ^1^. While the etiology of SMC has been examined in numerous studies ^2–4^, a recent study has also suggested that SMC are associated with driving impairment. A Japanese community-based cohort study also found cross-sectional associations of SMC with vehicle collisions and near-miss traffic incidents among older drivers ^5,6^. In these studies, SMC was assessed using five yes/no questions, and clear dose–response associations were observed independent from objectively measured cognitive impairments: as the SMC score (the number of SMC positive responses) increased from zero to five, the proportion of participants reporting recent vehicle collisions (within two years) and near-miss incidents (within one year) increased (vehicle collisions: 6.8% to 15.8%; near-miss incidents: 44.8% to 79.3%) ^5,6^. Although further evidence is needed to establish the mechanisms linking SMC and driving safety, understanding how older drivers with SMC perceive their own driving ability may provide valuable insight into behavioral manifestations of early cognitive decline. If older drivers with SMC fail to recognize problems in their driving despite an increased risk of crashes, targeted education and interventions may be warranted.

To our knowledge, few studies have explored the subjective experiences of older drivers with SMC. One survey-based study conducted on drivers with and without SMC reported that those with SMC were more likely to feel like another vehicle will suddenly appear; overlook or do not notice in time pedestrians and obstacles; get lost or panic when driving on an unfamiliar road; and not be able to respond to dangerous situations immediately ^7^. These perceptions are consistent with previously reported associations between SMC and near-miss traffic incidents ^5,6^, such as almost hitting pedestrians or obstacles when turning. However, how older drivers with SMC perceive their own driving ability has not yet been examined. Driving anxiety is also common among older adults ^8^. Previous research has identified aging, sensory (visual and auditory) function, and physical capability as correlates of driving anxiety ^9^, but whether SMC is associated with driving anxiety also remains unknown.

Therefore, this study aimed to examine the association of SMC with self-perceived decline in driving ability, and secondly, its relationship with driving engagement —defined as not driving, driving with anxiety, and driving without anxiety — in challenging driving situations. Although driving anxiety is heterogeneous and lacks a consensus definition, ^8,10,11^ we defined it as self-reported worry while driving.

## 2. Material and Methods

### 2.1 Participants

This is a cross-sectional study from a community-based cohort study, National Center for Geriatrics and Gerontology, which aims to establish a screening system for geriatric syndromes and validate evidence-based interventions for their prevention. This study has been described elsewhere ^12^. During 2015–2018, 19,598 community-dwelling older adults aged ≥ 65 years participated in National Center for Geriatrics Gerontology-Study of Geriatrics Syndrome (NCGG-SGS) from Obu City, Takahama City, Tokai City, and Toyoake City in Aichi Prefecture, Japan. Surveys in Obu City and Takahama City were conducted from 2015 to 2016, while those in Toyoake City and Tokai City were conducted from 2017 to 2018. This study targeted older drivers who don’t have a severe medical condition, and drive in at least one of six predefined challenging situations. Participants were excluded if they were non-drivers (n = 5826); habitually did not drive regardless of having driving license (n = 9); had a self-reported basic activity of daily living (BADL) disability (n = 10); a medical history that included stroke and dementia (n = 772); a general cognitive impairment (Mini-Mental State Examination score [MMSE] < 21; n = 130);^13^ did not drive in one of the above all six driving situations (n = 158) and thus cannot be identified as whether or not they have driving anxiety in these situations; or missing data for any of the variables used in our study (n = 574). In total, 12,282 participants were included in the analysis. This study was conducted according to the Declaration of Helsinki guidelines. The National Center for Geriatrics and Gerontology research ethics committee approved the study protocol. All the participants provided written informed consent.

### 2.2 Measurement

#### 2.2.1 Self-perceived decline in driving ability

Self-perceived decline in driving ability was assessed using three yes/ no questions:

1. “Do you feel a decline in your driving ability compared to 2 years ago?”
2. “Compared to the past, do you feel that situations in which you might have a vehicle collision have increased?”
3. “Have you ever experienced difficulties with driving operations, such as steering, accelerating, or braking?”

#### 2.2.2 Driving engagement in six driving situations

Driving engagement was assessed regarding six challenging driving situations: rain, highways, lane changing, long periods of driving (two or more continuous hours), dark nights, and unfamiliar roads. Participants were first asked whether they currently drove in each of these situations (“Do you drive in …?”; yes/no). Those who answered “yes” were further asked whether they felt anxiety while driving in each situation (“Do you feel anxiety about driving in …?”; yes/no). Responses to each situation were categorized as not driving (in that situation), driving with anxiety, or driving without anxiety.

#### 2.2.3 Subjective Memory Concerns

As with our previous study, SMC were assessed using five questions derived from standardized measures of memory loss: the Geriatric Depression Scale (GDS) ^14^, the Cambridge Mental Disorders of the Elderly Examination (CAMDEX) questionnaire ^15^, and the Subjective Memory Complaints scale ^16,17^. Participants responded “yes” or “no” to the following questions:

1. “Do you feel you have more problems with memory than most?”
2. “Do you have any difficulty with your memory?”
3. “Do you forget where you have left things more than you used to?”
4. “Do you forget the names of close friends or relatives?”
5. “Do other people find you forgetful?”

The number of “yes” responses, zero to five, was used as an explanatory variable of SMC score.

#### 2.2.4 Experience of vehicle collisions and near-miss traffic incidents

The participants were asked whether they had experienced vehicle collisions in the past two years (yes/no) and near-miss traffic incidents in the past year (yes/no). Near-miss traffic incidents were identified from 12 situations ^5,6^ (**Table A.1**) and participants reporting one or more such events were categorized as having experienced a near-miss traffic incident.

#### 2.2.5 Covariates

Sociodemographic variables (age, sex, and years of education) and health-related covariates were selected with reference to factors associated with safe driving ^18^. These variables were assessed via face-to-face interviews and functional tests conducted by trained staff. Eye disease was self-reported based on the presence of diseases, such as glaucoma and cataract. Hearing difficulty was assessed using a question from the Hearing Handicap Inventory for the Elderly Screening Version (HHIE-S) ^19^: Do you have difficulty hearing when someone speaks in a whisper? (possible answers included yes, sometimes, or no). The number of medications was self-reported, and ≥ 5 medications taken was identified as polypharmacy ^20^. Sleep duration was calculated by the difference between self-reported usual time to go to sleep and waking times and categorized into 3 levels (≥ 7 hours, 6.0-6.9 hours, or < 6 hours per night), following literature linking acute sleep deprivation and at-fault motor vehicle collision involvement ^21^. Excessive daytime sleepiness was assessed using the question, “how often do you experience daytime sleepiness that causes difficulty staying awake?”, with the following options in response: ≥ 3 days a week, 1 or 2 days/week, < 1 days/week, or never. These responses were dichotomized into ≥ 1 day/week and < 1 day/week.

Objective cognitive impairment (OCI) was assessed by neuropsychological tests using the National Center for Geriatrics and Gerontology-Functional Assessment Tool, described elsewhere ^22^. Four cognitive domains were evaluated using tablet versions: memory (word list memory–I [immediate recognition] and word list memory–II [delayed recall]), attention (Trail Making Test [TMT] part), executive function (TMT part B), and processing speed (Symbol Digit Substitution Test). Participants scoring below standardized thresholds on 1 or more domain were classified as having OCI.

### 2.3 Statistical Analysis

Comparison of participants’ characteristics and outcomes according to the SMC score were conducted using the Cochran-Armitage trend test. As this test is applicable to binominal variables, only representative answers were analyzed (e.g., < 6 hours of sleep, “yes” answer of hearing difficulty) when applied to three-categories variables. Associations of the SMC score (and each SMC question) with self-rated driving performance were examined using binomial logistic regression models in both crude and fully adjusted models by age, sex, years of education, eye diseases, hearing difficulty, polypharmacy, sleep duration, excessive daytime sleepiness, and OCI. Odds ratios (OR) and 95% confidence intervals (CI) were calculated, using 0 SMC score or “no” answers as the reference categories. Associations of the SMC score and each SMC question with driving engagement across six challenging driving situations were examined in multiple logistic regression models adjusting for all covariates. Driving without anxiety was set as the reference category for each of the driving situations.

Because experiences of vehicle collisions and near-miss traffic incidents in recent years may act as intermediate factors in the association of SMC with perceived decline in driving ability and driving engagement, these variables were not adjusted for in the regression models. As a sub-analysis, logistic regression was repeated among participants who had not experienced vehicle collisions within two years or near-miss incidents within one year to examine direct associations between SMC and outcomes. Given the cross-sectional design, mediation analysis among SMC, collisions, near-misses, perceived decline, and driving engagement was not conducted. The Cochran-Armitage trend test was conducted using R studio, and the other analyses were conducted using SPSS version 27 (IBM Corp., Armonk, NY, USA). The level of statistical significance was set at P < 0.05.

## 3. Results

The group mean characteristics of the 12,282 participants are summarized in **Table 1** (72.5 ± 5.2 years old, 42.7 % female, and 12.0 ± 2.4 years of education). The number of participants with zero to five SMC score was 4355 (35.5 %), 3258 (26.5 %), 2243 (18.3 %), 1455 (11.8 %), 758 (6.2 %), and 213 (1.7 %), respectively. The Cochran-Armitage trend test showed that as the SMC score increased, the proportion of those who were male, had self-reported eye disease or hearing difficulty, polypharmacy, < 6 hr of sleep duration, EDS, and OCI increased (P *<* 0.001).

**Table 1.**
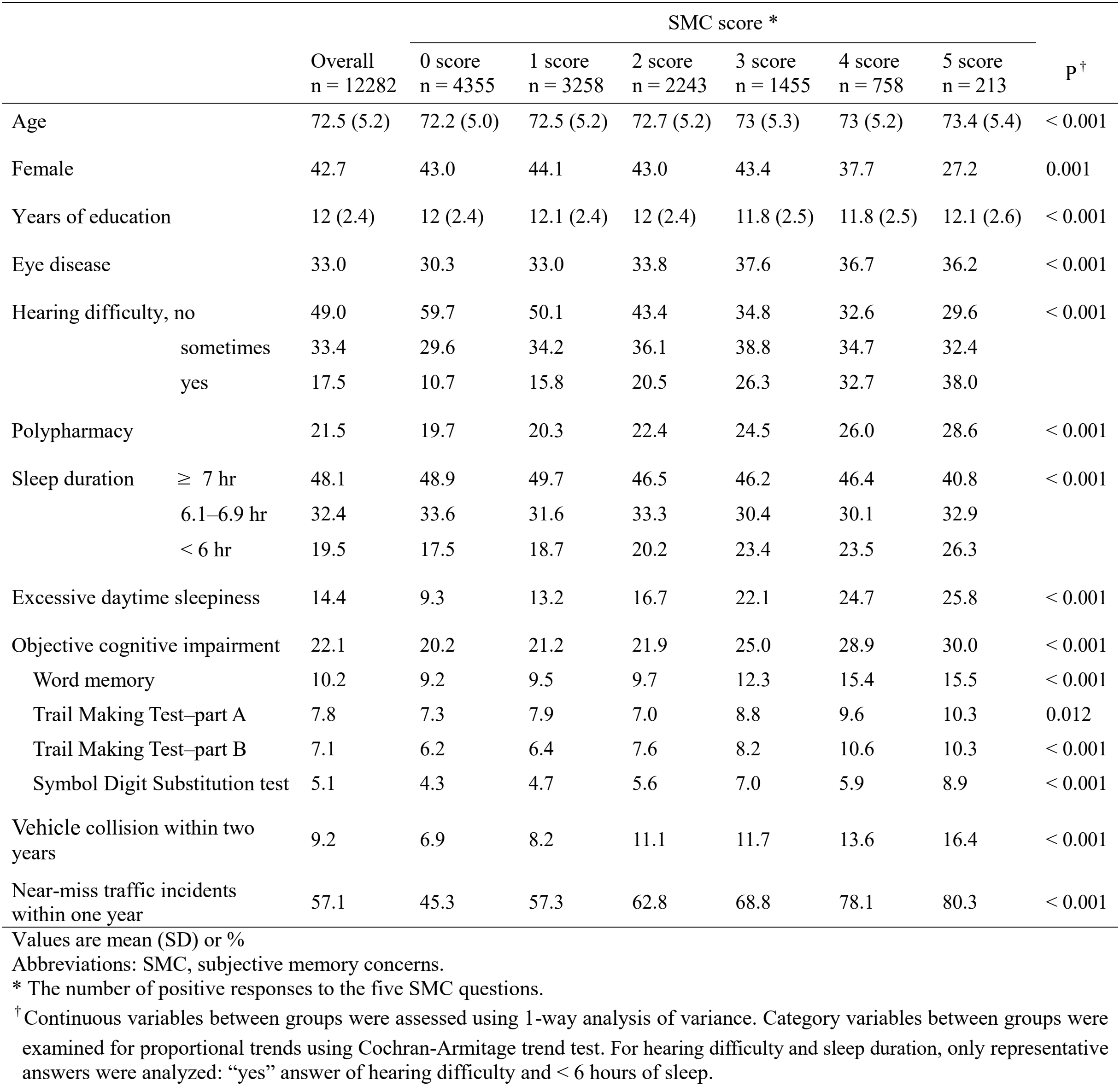
Characteristics of participants by SMC score.

|  |  | SMC score * |  |  |  |  |  |  |
|  | Overall<br>n = 12282 | 0 score<br>n = 4355 | 1 score<br>n = 3258 | 2 score<br>n = 2243 | 3 score<br>n = 1455 | 4 score<br>n = 758 | 5 score<br>n = 213 | P<sup>†</sup> |
|---|---|---|---|---|---|---|---|---|
| Age | 72.5 (5.2) | 72.2 (5.0) | 72.5 (5.2) | 72.7 (5.2) | 73 (5.3) | 73 (5.2) | 73.4 (5.4) | < 0.001 |
| Female | 42.7 | 43.0 | 44.1 | 43.0 | 43.4 | 37.7 | 27.2 | 0.001 |
| Years of education | 12 (2.4) | 12 (2.4) | 12.1 (2.4) | 12 (2.4) | 11.8 (2.5) | 11.8 (2.5) | 12.1 (2.6) | < 0.001 |
| Eye disease | 33.0 | 30.3 | 33.0 | 33.8 | 37.6 | 36.7 | 36.2 | < 0.001 |
| Hearing difficulty, no | 49.0 | 59.7 | 50.1 | 43.4 | 34.8 | 32.6 | 29.6 | < 0.001 |
| sometimes | 33.4 | 29.6 | 34.2 | 36.1 | 38.8 | 34.7 | 32.4 |  |
| yes | 17.5 | 10.7 | 15.8 | 20.5 | 26.3 | 32.7 | 38.0 |  |
| Polypharmacy | 21.5 | 19.7 | 20.3 | 22.4 | 24.5 | 26.0 | 28.6 | < 0.001 |
| Sleep duration ≥ 7 hr | 48.1 | 48.9 | 49.7 | 46.5 | 46.2 | 46.4 | 40.8 | < 0.001 |
| 6.1–6.9 hr | 32.4 | 33.6 | 31.6 | 33.3 | 30.4 | 30.1 | 32.9 |  |
| < 6 hr | 19.5 | 17.5 | 18.7 | 20.2 | 23.4 | 23.5 | 26.3 |  |
| Excessive daytime sleepiness | 14.4 | 9.3 | 13.2 | 16.7 | 22.1 | 24.7 | 25.8 | < 0.001 |
| Objective cognitive impairment | 22.1 | 20.2 | 21.2 | 21.9 | 25.0 | 28.9 | 30.0 | < 0.001 |
| Word memory | 10.2 | 9.2 | 9.5 | 9.7 | 12.3 | 15.4 | 15.5 | < 0.001 |
| Trail Making Test–part A | 7.8 | 7.3 | 7.9 | 7.0 | 8.8 | 9.6 | 10.3 | 0.012 |
| Trail Making Test–part B | 7.1 | 6.2 | 6.4 | 7.6 | 8.2 | 10.6 | 10.3 | < 0.001 |
| Symbol Digit Substitution test | 5.1 | 4.3 | 4.7 | 5.6 | 7.0 | 5.9 | 8.9 | < 0.001 |
| Vehicle collision within two years | 9.2 | 6.9 | 8.2 | 11.1 | 11.7 | 13.6 | 16.4 | < 0.001 |
| Near-miss traffic incidents within one year | 57.1 | 45.3 | 57.3 | 62.8 | 68.8 | 78.1 | 80.3 | < 0.001 |

Values are mean (SD) or %
Abbreviations: SMC, subjective memory concerns.
\* The number of positive responses to the five SMC questions.
<sup>†</sup> Continuous variables between groups were assessed using 1-way analysis of variance. Category variables between groups were examined for proportional trends using Cochran-Armitage trend test. For hearing difficulty and sleep duration, only representative answers were analyzed: “yes” answer of hearing difficulty and < 6 hours of sleep.

SMC score and self-perceived declines in driving ability are described in **Figure 1**. Participants with a higher SMC score were more likely to perceive a decline in their driving ability (P < 0.001 in Cochrane-Armitage test) and to report increased numbers of situations in which they might have a vehicle collision (P < 0.001 in Cochrane-Armitage test) compared to previously. They also reported more difficulties with driving operations, though the overall percentages were relatively low. The logistic regression model showed the SMC score was significantly associated with a higher OR of self-perceived decline in driving ability (all P for trend < 0.001, **Table 2**). Although the percentage of “yes” responses were reduced in the subset analysis, similar results were obtained after exclusion of the participants who experienced vehicle collisions within two years or near-miss traffic incidents within one year (**Fig. A.1 and Table A.2**). All five SMC questions were individually associated with increased OR of self-perceived decline in driving ability (**Table A.3**).

**Figure 1.**
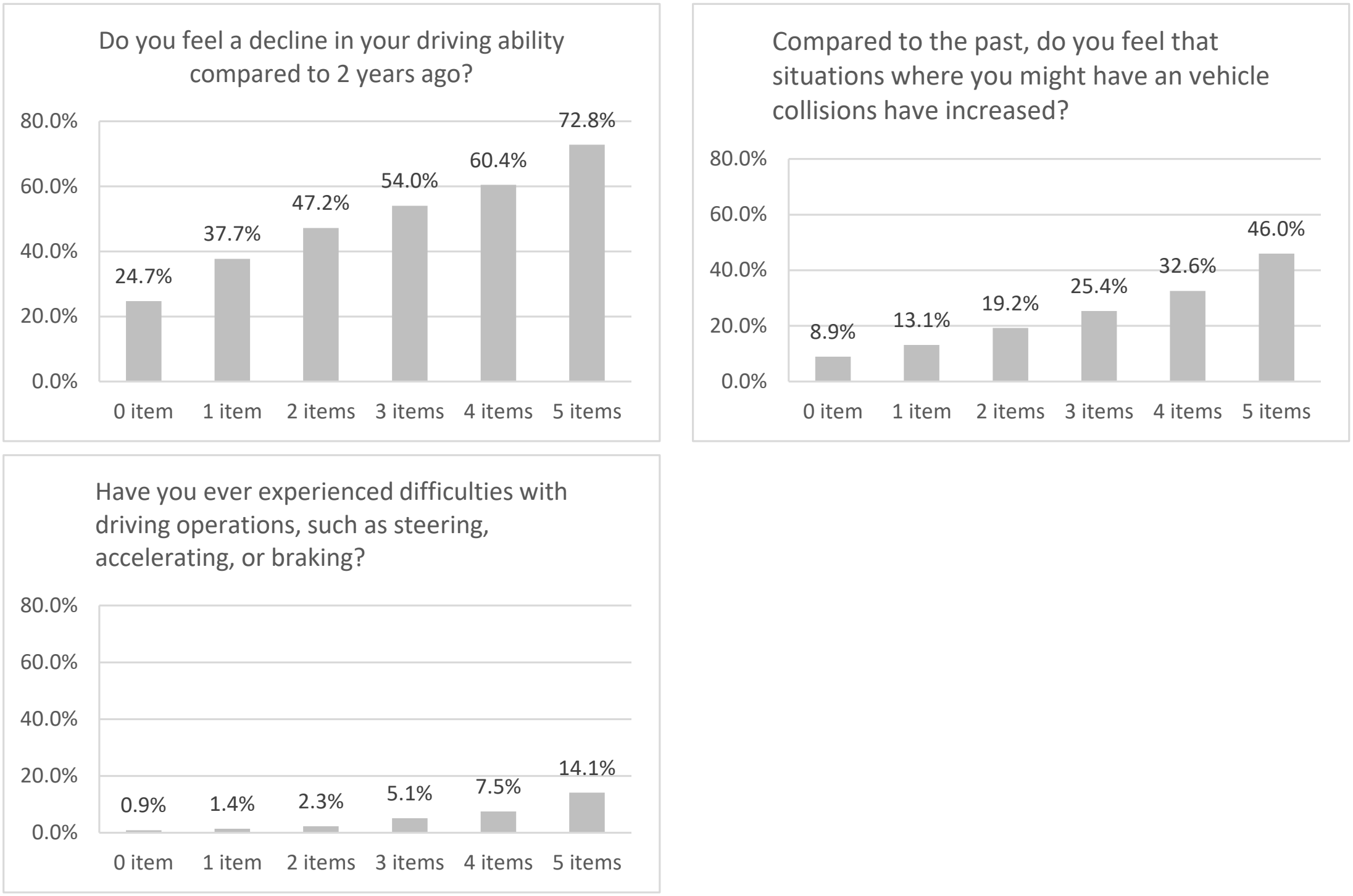
SMC score and self-perceived decline in driving ability among all participants (n = 12282). The X-axis shows the number of “yes” responses to the five SMC questions. The percentage of the y-axis indicates the proportion of participants answering “yes” to each driving ability question. Cochran-Armitage trend test showed P < 0.001 in all tests. SMC, subjective memory concerns.

**Table 2.** Logistic regression model for the associations of SMC score with self-perceived decline in driving ability in all participants (n = 12282)

|  | Do you feel a decline in your driving ability compared to 2 years ago? |  |  |  | Compared to the past, do you feel that situations in which you might have an vehicle collision have increased? |  |  |  | Have you ever experienced difficulties with driving operations, such as steering, accelerating, or braking? |  |  |  |
|  | Crude |  | Adjusted |  | Crude |  | Adjusted |  | Crude |  | Adjusted |  |
|  | OR (95% CI) | P | OR (95% CI) | P | OR (95% CI) | P | OR (95% CI) | P | OR (95% CI) | P | OR (95% CI) | P |
|---|---|---|---|---|---|---|---|---|---|---|---|---|
| SMC score (ref: 0 item) |  |  |  |  |  |  |  |  |  |  |  |  |
| 1 item | **1.84 (1.67–2.03)** | **< 0.001** | **1.77 (1.6–1.95)** | **< 0.001** | **1.55 (1.34–1.79)** | **< 0.001** | **1.50 (1.29–1.73)** | **< 0.001** | **1.55 (1.01–2.39)** | **0.046** | **1.43 (0.93–2.2)** | **0.106** |
| 2 items | **2.72 (2.44–3.03)** | **< 0.001** | **2.54 (2.27–2.83)** | **< 0.001** | **2.43 (2.10–2.82)** | **< 0.001** | **2.31 (1.99–2.68)** | **< 0.001** | **2.63 (1.73–3.99)** | **< 0.001** | **2.32 (1.52–3.53)** | **< 0.001** |
| 3 items | **3.58 (3.16–4.05)** | **< 0.001** | **3.19 (2.81–3.62)** | **< 0.001** | **3.47 (2.97–4.07)** | **< 0.001** | **3.20 (2.72–3.76)** | **< 0.001** | **5.93 (4.00–8.78)** | **< 0.001** | **4.79 (3.21–7.15)** | **< 0.001** |
| 4 items | **4.65 (3.96–5.46)** | **< 0.001** | **4.10 (3.48–4.83)** | **< 0.001** | **4.94 (4.11–5.94)** | **< 0.001** | **4.41 (3.65–5.33)** | **< 0.001** | **9.00 (5.94–13.63)** | **< 0.001** | **7.33 (4.78–11.22)** | **< 0.001** |
| 5 items | **8.13 (5.97–11.08)** | **< 0.001** | **7.07 (5.17–9.66)** | **< 0.001** | **8.71 (6.53–11.63)** | **< 0.001** | **7.38 (5.50–9.90)** | **< 0.001** | **18.14 (11.02–29.86)** | **< 0.001** | **15.24 (9.1–25.5)** | **< 0.001** |
| P for trend |  | **< 0.001** |  | **< 0.001** |  | **<0.001** |  | **< 0.001** |  | **<0.001** |  | **< 0.001** |
| Age |  |  | 1.02 (1.02–1.03) | < 0.001 |  |  | 1.01 (1.00–1.02) | 0.250 |  |  | 1.03 (1.01–1.06) | 0.005 |
| Sex (ref: Female) |  |  | 1.00 (0.92–1.08) | 0.909 |  |  | 1.40 (1.26–1.57) | < 0.001 |  |  | 0.57 (0.44–0.73) | < 0.001 |
| Years of education |  |  | 1.01 (1.00–1.03) | 0.072 |  |  | 1.04 (1.02–1.06) | < 0.001 |  |  | 1.01 (0.96—1.07) | 0.624 |
| Eye disease (ref: No) |  |  | 1.14 (1.05–1.24) | 0.002 |  |  | 1.14 (1.02–1.27) | 0.018 |  |  | 0.98 (0.76–1.27) | 0.890 |
| Hearing difficulty (ref: No) |  |  |  |  |  |  |  |  |  |  |  |  |
| Sometimes |  |  | 1.33 (1.22–1.44) | < 0.001 |  |  | 1.15 (1.03–1.29) | 0.014 |  |  | 1.62 (1.22–2.14) | 0.001 |
| Yes |  |  | 1.35 (1.22–1.51) | < 0.001 |  |  | 1.26 (1.10–1.45) | 0.001 |  |  | 1.61 (1.17–2.22) | 0.003 |
| Polypharmacy (ref: No) |  |  | 1.06 (0.96–1.17) | 0.228 |  |  | 0.97 (0.85–1.09) | 0.580 |  |  | 1.21 (0.92–1.60) | 0.167 |
| Sleep duration (ref: ≥7 hr) |  |  |  |  |  |  |  |  |  |  |  |  |
| 6.1–6.9 hr |  |  | 0.95 (0.87–1.03) | 0.220 |  |  | 0.93 (0.83–1.05) | 0.237 |  |  | 0.70 (0.52–0.94) | 0.017 |
| <6 hr |  |  | 0.93 (0.84–1.03) | 0.190 |  |  | 1.07 (0.94–1.23) | 0.291 |  |  | 1.04 (0.77–1.40) | 0.788 |
| Excessive daytime sleepiness (ref: <1 day/week) |  |  | 1.23 (1.10–1.36) | < 0.001 |  |  | 1.22 (1.07–1.39) | 0.003 |  |  | 1.26 (0.94–1.68) | 0.116 |
| OCI (ref: No) |  |  | 1.05 (0.96–1.15) | 0.321 |  |  | 1.12 (1.00–1.26) | 0.053 |  |  | 1.50 (1.16–1.94) | 0.002 |

SMC, subjective memory concerns; OCI, objective cognitive impairment
Adjusted model was forced-entry method.

The percentage of driving engagement in challenging driving situations as a function of the SMC score is described in **Figure 2**. The Cochran-Armitage trend test showed that the proportion of participants reporting driving anxiety increased with the SMC score across all six driving situations (all P < 0.001). Driving anxiety was most frequently reported when driving in rain, changing lanes, at dark nights, and on unfamiliar roads. The proportion of participants who did not drive in a given driving situation did not change proportionally with the SMC score except for driving long periods (P < 0.001). Multiple logistic regression models showed that the SMC score was associated with higher OR of driving anxiety in all situations (all P for trend < 0.001), whereas it was not clearly associated with not driving (**Figure 3**). After excluding those who experienced vehicle collisions within two years or near-miss traffic incidents within one year, similar results were obtained, though the 95% CIs became wider than those in the overall participants’ analysis (**Figure A.2 and A.3**). All of the SMC questions were respectively associated with increased OR of driving anxiety in each situation, whereas the associations with not driving were inconsistent across the six driving situations (**Table A.4**).

**Figure 2.**
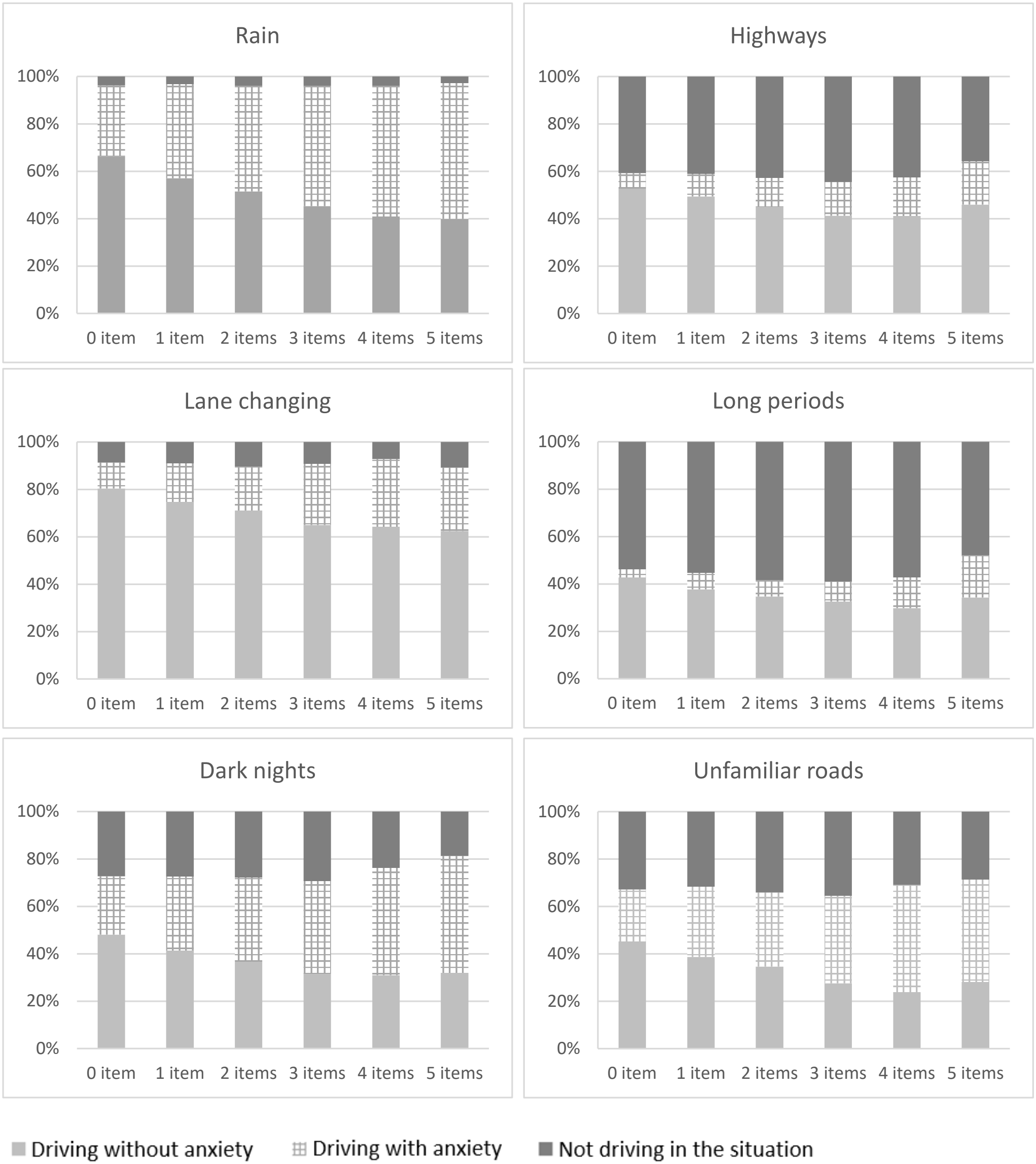
SMC score and driving engagement in challenging driving situations among all participants (n = 12282). X-axis is the number of “yes” responses to the five SMC questions. Cochran-Armitage trend test showed P < 0.001 for driving with anxiety across all situations. SMC, subjective memory concerns.

**Figure 3.**
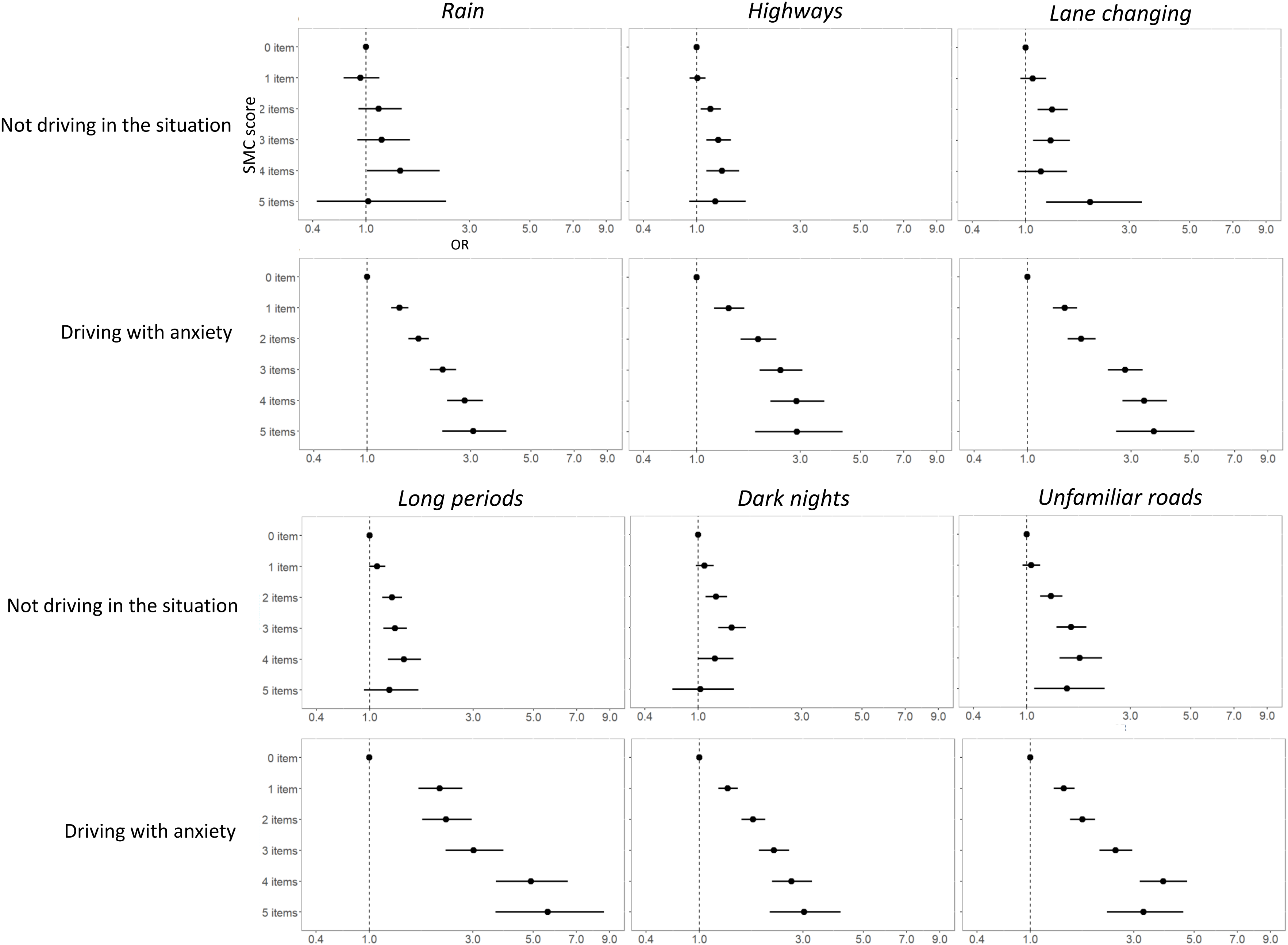
Multiple logistic regression models for the associations between SMC score and driving engagement across six driving situations among all participants (n = 12282). “Driving without anxiety” was set as the reference category for the dependent variable, and zero SMC score was set as the reference for the independent variable. Models were adjusted for age, sex, years of education, eye disease, hearing difficulty, polypharmacy, sleep duration, excessive daytime sleepiness, and objective cognitive impairment.

## 4. Discussion

This study examined the associations of SMC with self-perceived declines in driving ability and driving engagement in challenging driving situations. The findings showed that participants with a higher SMC score were more likely to self-report a decline in their driving ability and to report increased opportunities in which they might have a vehicle collision. They were additionally more likely to have driving anxiety, particularly in situations such as driving in rain, lane changing, nighttime driving, and driving on unfamiliar roads. These associations remained significant even after adjusting for covariates and after excluding those who experienced vehicle collisions within two years or near-miss traffic incidents within one year.

### 4.1 SMC and perceived decline in driving ability

Older drivers with SMC, especially those who feel SMC in various settings, were more likely to perceive a decline in their driving ability and to report an increase in the number of situations in which they might have a vehicle collision. However, the proportion of participants who reported difficulty in driving operations was relatively small. An Australian study similarly reported minimal differences in on-road performance by SMC level assessed using Memory Complaint Questionnaire (MAC-Q) ^23, 24^. Thus, SMC may not substantially affect basic driving operations, but rather contribute to a perceived decline in other aspects of driving ability. A systematic review reported older drivers tend to rate their driving abilities highly and often overestimate them ^25^, but older drivers with SMC may not have such a tendency. The present findings also showed that older drivers with SMC were more likely to feel driving anxiety particularly under visually and cognitively demanding conditions such as rain, lane changing, nighttime driving, and driving on unfamiliar roads. These driving situations are generally considered to place greater demands on attention and visual information processing, partly due to the narrowed effective field of view and increased difficulty in predicting environmental hazards. Therefore, SMC may reflect subtle declines in visual processing or visuospatial attention, leading to self-perceived decline in driving ability and increased driving anxiety.

### 4.2 Possible mechanisms underlying the findings

There is supporting evidence that SMC may reflect disruptions in visual and attentional processing. Numerous studies have reported associations between eye movement parameters and cognitive function ^26,27^, and recent work suggests that eye-tracking metrics can aid in the detection of SCD ^28^. Moreover, a critical review demonstrated a close link between the control of tracking eye movements and visual selective attention ^29^. Although, to our knowledge, the relationship between SMC and eye-movement characteristics has not been examined, older drivers with SMC may exhibit subtle abnormalities in eye-movement control and visual selective attention, which could delay hazard detection of pedestrians or vehicles. This hypothesis can explain the mechanism of the previous findings described in Introduction ^5–7^. Future studies should investigate the associations between SMC and eye-movement indices to clarify the mechanisms linking SMC with perceived decline in driving ability and driving anxiety.

### 4.3 SMC and driving engagement

The SMC score was also clearly associated with driving anxiety in several challenging driving situations, whereas it was not consistently associated with not driving in these situations. Although older drivers with SMC were less likely to drive on unfamiliar roads, no consistent trend was observed for other conditions. These findings suggest that SMC is a correlate of driving anxiety, particularly in certain challenging situations, and to a lesser extent a correlate of not driving on unfamiliar roads. Most participants did not report difficulties with driving operations regardless of the SMC score, which may explain the weak associations with not driving. The relatively wide 95% CIs for not driving on highways, during long drives, and at night among participants with five SMC score indicate limited statistical power in these subgroups. A New Zealand survey reported that older drivers with moderate to severe driving anxiety tend to drive less frequently and for shorter distances than those with mild or no driving anxiety ^8^, suggesting that older drivers with SMC may similarly reduce driving exposure. They may feel driving anxiety and adjust their driving behaviors accordingly, but further evidence is needed to identify which specific aspects of driving ability are affected by SMC and what compensatory behaviors may help prevent collisions.

### 4.4 Strength and limitations

A major strength of this study is that it is the first to examine the association of SMC with both self-perceived decline in driving ability and driving engagement in a large sample of community-dwelling older drivers. This study also has some limitations. First, this study assessed self-perceived declines in driving ability and driving engagement by yes/no question without evaluating the severity or specific details, and we could not explore the nuanced associations. Second, although the six driving situations examined in this study reflect commonly recognized challenging conditions, the selection was constrained by the available questionnaire items, and other potentially relevant situations were not assessed. Third, the reasons for not driving in certain situations were not assessed: thus, this study may have overlooked driving anxiety, especially among participants who drive in fewer situations. Participants may also not need to drive the situation habitually. Fourth, this was a cross-sectional study, and the causal relationship of SMC with self-perceived decline in driving ability and driving engagement could not be determined. However, the consistent clear associations between SMC and driving-related outcomes ―including self-reported vehicle collisions ^5,6^, near-miss incidents ^5,6^, self-perceived decline in driving ability, and driving anxiety― suggest that SMC may represent an early behavioral marker of driving impairment.

## 5. Conclusions

In conclusion, SMC in older drivers was clearly associated with perceived decline in driving ability and driving anxiety in challenging driving situations. This enhances our understanding of how older drivers with SMC perceive their own driving. Although such drivers may attempt to compensate by being more cautious, further evidence is needed to clarify which specific aspects of driving ability are affected by SMC and what older drivers with SMC should be careful of when driving. Our findings indicate that SMC is not merely a pre-clinical sign of mild cognitive impairment or dementia, but may also serve as an early behavioral marker relevant to driving safety, which highlights the potential value of SMC screening to identify older drivers at risk of driving impairment.

## Data Availability

The datasets generated during and/or analyzed during the current study are available from the corresponding author on reasonable request.

## Acknowledgments

The authors would like to thank the Obu City, Takahama City, Tokai City, and Toyoake City offices for their help with participant recruitment.

## Conflict of Interest Disclosures

None

## Author Contributions: CRediT

Conceptualization: SK, HS Formal analysis: SK

Funding acquisition: HS

Investigation: SK, KH

Methodology: SK, HS

Project administration: HS

Supervision: HS

Writing -original draft: SK

Writing -review & editing: KJA, JMW, KH, MM, CN, KF, DK, HS

## Funding sources

This work was supported by the Japan Agency for Medical Research and Development (grant no. 15dk0207019h0001, 15dk0107003h0003, 15dk0207004h0203, 18le0110004h0002, and 18dk0110021h0003); Research Funding for Longevity Sciences from the National Center for Geriatrics and Gerontology (grant no. 26-33, 27-22, 28-30, 29-31, and 29-42); Health and Labour Sciences research grants from the Japanese Ministry of Health, Labour, and Welfare (grant no. H29-ninchisho-ippan-002), and the Funds of Obu City Local Government. Kaarin Anstey is funded by Australian Research Council Fellowship (FL190100011).

## Consent Statement

This study was conducted according to the Declaration of Helsinki guidelines. The National Center for Geriatrics and Gerontology research ethics committee approved the study protocol. All the participants provided written informed consent.

## Declaration of generative AI in scientific writing

During the preparation of this work the authors used ChatGPT in order to improve readability and language. After using this tool, the authors reviewed and edited the content as needed and take full responsibility for the content of the publication.

## Research in Context

### 1. Systematic review

Previous studies have established SMC as a preclinical manifestation within the spectrum of subjective cognitive decline and as a risk marker for mild cognitive impairment and dementia. Emerging evidence has also linked SMC to driving-related outcomes, including vehicle collisions and near-miss traffic incidents. However, little is known about how older drivers with SMC perceive their own driving ability.

### 2. Interpretation

SMC showed a clear dose–response association with self-perceived decline in driving ability and driving anxiety across multiple challenging driving situations. Our findings suggest that SMC may reflect subtle changes in cognitive or attentional processes that influence drivers’ subjective evaluation of their driving competence.

### 3. Future directions

Research incorporating objective measures—such as on-road assessments, driving simulators, and eye-tracking indices—may help elucidate the mechanisms linking SMC to perceived and actual driving ability, as a clinical symptom of SMC, except for memory.

## Highlights

- How older drivers with subjective memory complaints (SMC) perceive their own driving remains unclear.
- Cross-sectional data from 12282 older Japanese drivers were analyzed.
- Older drivers with SMC were likely to perceive a decline in driving ability.
- SMC may serve as behavioral markers of perceived declines in driving safety.

## Notes

### Competing Interest Statement

The authors have declared no competing interest.

### Author Declarations

Ethics committee/IRB of National Center for Geriatrics and Gerontology research ethics committee gave ethical approval for this work.

## References

1. Mitchell AJ, Beaumont H, Ferguson D, Yadegarfar M, Stubbs B. Risk of dementia and mild cognitive impairment in older people with subjective memory complaints: meta-analysis. Acta Psychiatr Scand. Dec 2014;130(6):439–51. doi:10.1111/acps.12336

2. Cappa SF, Ribaldi F, Chicherio C, Frisoni GB. Subjective cognitive decline: memory complaints, cognitive awareness, and metacognition. Alzheimers Dement. Jul 25 2024;20(9):6622–6631. doi:10.1002/alz.13905

3. Jessen F, Amariglio RE, Buckley RF, et al. The characterisation of subjective cognitive decline. The Lancet Neurology. 2020;19(3):271–278. doi:10.1016/s1474-4422(19)30368-0

4. Pike KE, Cavuoto MG, Li L, Wright BJ, Kinsella GJ. Subjective cognitive decline: level of risk for future dementia and mild cognitive impairment, a meta-analysis of longitudinal studies. Neuropsychol Rev. Dec 2022;32(4):703–735. doi:10.1007/s11065-021-09522-3

5. Kurita S, Doi T, Harada K, et al. Motoric cognitive risk syndrome and traffic incidents in older drivers in Japan. JAMA Netw Open. Aug 1 2023;6(8):e2330475. doi:10.1001/jamanetworkopen.2023.30475

6. Kurita S, Doi T, Harada K, et al. Subjective memory concerns and car collisions: a cross-sectional cohort study among older Japanese drivers. Heliyon. 2024;10(12)doi:10.1016/j.heliyon.2024.e33080

7. Ohgami T, Yamagami T, Nakano T, Tanei S. A study on the relationship between subjective cognitive impairment and driving behavior of elderly drivers. Journal of Geriatric Pharmacy. 2021;4(1):1–8. (in Japanese) doi:10.34316/jsgp.4.1_1

8. Taylor JE, Connolly MJ, Brookland R, Samaranayaka A. Understanding driving anxiety in older adults. Maturitas. Dec 2018;118:51–55. doi:10.1016/j.maturitas.2018.10.008

9. Kose Y, Ikenaga M, Yamada Y, et al. Physical parameters and physical function in older drivers with driving-related anxiety: the Nakagawa Study. Nihon Ronen Igakkai Zasshi. 2020;57(4):475–483. (in Japanese) doi:10.3143/geriatrics.57.475

10. Clapp JD, Olsen SA, Danoff-Burg S, et al. Factors contributing to anxious driving behavior: The role of stress history and accident severity. Journal of Anxiety Disorders. 2011;25(4):592–598. doi:10.1016/j.janxdis.2011.01.008

11. Măirean C. Fear and avoidance of driving among drivers involved in a road traffic crash. The role of traumatic fear and driving cognitions. Transportation Research Part F: Traffic Psychology and Behaviour. 2020;74:322–329. doi:10.1016/j.trf.2020.08.026

12. Shimada H, Makizako H, Doi T, Tsutsumimoto K, Lee S, Suzuki T. Cognitive impairment and disability in older Japanese adults. PLoS One. 2016;11(7):e0158720. doi:10.1371/journal.pone.0158720

13. Perneczky R, Wagenpfeil S, Komossa K, Grimmer T, Diehl J, Kurz A. Mapping scores onto stages: mini-mental state examination and clinical dementia rating. Am J Geriatr Psychiatry. Feb 2006;14(2):139–44. doi:10.1097/01.JGP.0000192478.82189.a8

14. Yesavage JA, Brink TL, Rose TL, et al. Development and validation of a geriatric depression screening scale: a preliminary report. J Psychiatr Res. 1982;17(1):37–49.

15. Roth M, Tym E, Mountjoy CQ, et al. CAMDEX. A standardised instrument for the diagnosis of mental disorder in the elderly with special reference to the early detection of dementia. Br J Psychiatry. Dec 1986;149:698–709. doi:10.1192/bjp.149.6.698

16. de Jager CA, Budge MM. Stability and predictability of the classification of mild cognitive impairment as assessed by episodic memory test performance over time. Neurocase. Feb 2005;11(1):72–9. doi:10.1080/13554790490896820

17. Schmand B, Jonker C, Hooijer C, Lindeboom J. Subjective memory complaints may announce dementia. Neurology. Jan 1996;46(1):121–5. doi:10.1212/wnl.46.1.121

18. Boot WR, Stothart C, Charness N. Improving the safety of aging road users: a mini-review. Gerontology. 2014;60(1):90–6. doi:10.1159/000354212

19. Ventry IM, Weinstein BE. The hearing handicap inventory for the elderly: a new tool. Ear Hear. May-Jun 1982;3(3):128–34. doi:10.1097/00003446-198205000-00006

20. Gnjidic D, Hilmer SN, Blyth FM, et al. Polypharmacy cutoff and outcomes: five or more medicines were used to identify community-dwelling older men at risk of different adverse outcomes. J Clin Epidemiol. Sep 2012;65(9):989–95. doi:10.1016/j.jclinepi.2012.02.018

21. Tefft BC. Acute sleep deprivation and culpable motor vehicle crash involvement. Sleep. Oct 1 2018;41(10)doi:10.1093/sleep/zsy144

22. Makizako H, Shimada H, Park H, et al. Evaluation of multidimensional neurocognitive function using a tablet personal computer: test-retest reliability and validity in community-dwelling older adults. Geriatr Gerontol Int. Oct 2013;13(4):860–6. doi:10.1111/ggi.12014

23. Crook TH, 3rd, Feher EP, Larrabee GJ. Assessment of memory complaint in age-associated memory impairment: the MAC-Q. Int Psychogeriatr. Fall 1992;4(2):165–76. doi:10.1017/s1041610292000991

24. Kurita S, Eramudugolla R, Wood J, Anstey KJ. On-road driving performance in older drivers with subjective memory concerns. Preprint posted online August 13, 2025. Available at SSRN: https://ssrn.com/abstract=5388349 doi:10.2139/ssrn.5388349

25. Huang G, Luster M, Karagol I, Park JW, Pitts BJ. Self-perception of driving abilities in older age: A systematic review. Transportation Research Part F: Traffic Psychology and Behaviour. 2020;74:307–321. doi:10.1016/j.trf.2020.08.020

26. Pereira ML, Camargo M, Aprahamian I, Forlenza OV. Eye movement analysis and cognitive processing: detecting indicators of conversion to Alzheimer’s disease. Neuropsychiatr Dis Treat. 2014;10:1273–85. doi:10.2147/NDT.S55371

27. Tao L, Wang Q, Liu D, Wang J, Zhu Z, Feng L. Eye tracking metrics to screen and assess cognitive impairment in patients with neurological disorders. Neurol Sci. Jul 2020;41(7):1697–1704. doi:10.1007/s10072-020-04310-y

28. Hao C, Zhang X, An J, et al. An effective screening model for subjective cognitive decline in community-dwelling older adults based on gait analysis and eye tracking. Front Aging Neurosci. 2024;16:1444375. doi:10.3389/fnagi.2024.1444375

29. Souto D, Kerzel D. Visual selective attention and the control of tracking eye movements: a critical review. J Neurophysiol. May 1 2021;125(5):1552–1576. doi:10.1152/jn.00145.2019

